# Causal evidence for cortico-striatal circuits underlying motor function in humans

**DOI:** 10.64898/2026.11.28.26369167

**Authors:** Pierluigi Selvaggi, Martin Osugo, Mario Severino, Ottavia Dipasquale, Uzma Zahid, Thomas Whitehurst, Ellis Onwordi, George E. Chapman, Valeria Finelli, Ben Statton, Matthew B. Wall, Robin Murray, Tiago Reis Marques, Mattia Veronese, Mitul A. Mehta, Oliver D. Howes

## Abstract

Motor function is critical for survival, and dysfunction is commonly seen in schizophrenia, Parkinson’s Disease, and other neuropsychiatric disorders. Dopamine D2 receptor (D_2_R) and cortico-striatal circuits are thought to be central to motor function, but the relationship between D_2_R antagonism, brain function, and behavior in humans remains poorly understood. In a randomized, double-blind, placebo-controlled, crossover study, we investigated the effects of sustained D_2_R blockade on brain activity including cortico-striatal functional connectivity and motor function in healthy volunteers. Twenty-five participants were titrated to receive daily oral doses of amisulpride (400 mg) or placebo for one week. Arterial spin labeling (ASL) and resting-state functional MRI (rsfMRI) were acquired after each session, along with [¹¹C]-PHNO PET to measure D_2_R occupancy in a subset of participants. Pharmacokinetic/pharmacodynamic (PK/PD) modeling was used to generate receptor occupancy. We found increased striatal cerebral blood flow (CBF) in the putamen and caudate. These perfusion changes were predicted by the PK/PD model with a monotonic relationship between D_2_R occupancy and perfusion changes. D_2_R antagonism led to parkinsonian-like motor impairments. Functional connectivity analyses revealed that D_2_R blockade reduced coupling between the putamen and motor cortex, which was associated with greater motor impairment. These findings provide novel *in vivo* evidence in humans that D_2_R blockade causes brain region-specific functional alterations associated with motor impairments and identify motor cortex-putamen circuits as underlying these. The findings are relevant for understanding the pathophysiology and treatment of various neuropsychiatric disorders.

**Significance Statement:** Drugs blocking dopamine receptors frequently cause motor impairment, yet the brain mechanisms linking receptor blockade to motor function have not been directly demonstrated in humans. In healthy volunteers receiving one week of amisulpride we found that dopamine-receptor blockade increased striatal perfusion as a monotonic function of D_2_R occupancy and reduced functional coupling between the striatum and motor cortex. This cortico-striatal decoupling tracked individual motor dysfunction. These findings identify the cortico-striatal circuit as a candidate mechanism for the motor dysfunction associated with dopamine-related neuropsychiatric disorders and antipsychotic medicines.

## Introduction

Motor function is central to behavior and impairments are disabling manifestations of neurological disorders such as dementia and Parkinson’s disease (1), and occur in psychiatric disorders associated with dopaminergic alterations such as schizophrenia and bipolar disorder (2). Motor dysfunction, in the form of extrapyramidal side-effects (EPSs), is independently associated with dopamine D_2_R blocking antipsychotics, which are frequently prescribed in these neurological and psychiatric disorders (3). Here, antipsychotics can worsen pre-existing motor impairments, leading to poor medication adherence and poorer functional outcomes (3). It is therefore critical that we better understand the dopaminergic mechanisms underlying both idiopathic and iatrogenic motor impairment in neuropsychiatric disorders.

Modulation of D_2_R on medium spiny neurons (MSNs) of the striatal indirect pathway, which are interconnected with the motor cortex, plays a central role in regulating motor behavior (4–6). Studies in rodents have shown that chronic blockade of D_2_R alters neuronal plasticity in the dorsal striatum, reducing the excitability of the indirect pathway and, in turn, altering the balance of striatal functional connections (7, 8). Functional magnetic resonance imaging (fMRI) studies in healthy humans align with pre-clinical evidence showing functional uncoupling between the striatum and cortical regions, including the motor cortex, after a single-dose antipsychotic challenge (9–11). Altered cortico-striatal connectivity is a replicated finding in patients with schizophrenia (6), such that it has been proposed as a prognostic marker (12, 13). Longitudinal studies in initially unmedicated patients with schizophrenia implicate the role of D_2_R blockade in altering cortico-striatal functional integration (14, 15). Similarly, dopaminergic dysfunction in Parkinson’s disease has been associated with reduced functional integration between the striatum and cortical sensorimotor regions (16, 17). However, studies in clinical samples make causal inferences about mechanisms challenging due to disease state and trait effects. Experimental studies in healthy individuals have typically relied on acute, single-dose pharmacological challenges, but it remains unclear whether the observed effects persist, diminish, or reverse when antagonism is sustained over time. This issue is particularly relevant considering that D_2_R blocking medicines, such as antipsychotic medications, are prescribed for long-term use to tens of millions of individuals globally (18).

FMRI measures hemodynamic responses resulting from neuronal activity, and vascular responses (19). Preclinical models have repeatedly shown a monotonic coupling between hemodynamic responses and electrophysiological measures (i.e., neurovascular coupling) (20, 21). Experiments in rodents and non-human primates suggest that dopaminergic signaling modulates the neurovascular response, such that stimulation of D_2_R inhibits the fMRI response in the basal ganglia, and D_2_R blockade shows the opposite pattern of effects (22–25).

It remains unknown if D_2_R manipulation alters neurovascular coupling mechanisms also in humans, how it relates to D_2_R occupancy, or if cortical-striatal uncoupling is associated with motor dysfunction. To address these issues, we assessed the effect of sustained D_2_R antagonism on fMRI measures in healthy volunteers who received daily amisulpride for one week, using a randomized, double-blind, placebo-controlled, crossover design. Amisulpride was selected as it is one of the most selective D_2/3_R antagonists in clinical use, with lower-affinity antagonism at 5-HT7 receptors (26, 27), allowing the observed effects to be attributed to dopamine receptor blockade rather than to off-target actions. Although amisulpride displays presynaptic selectivity at low doses, the dose used here (400 mg/day for seven days) lies within the antipsychotic range (28). We also tested the association of these effects with both striatal D_2_R occupancy and motor dysfunction.

## Results

### Effects of D_2_R blockade with amisulpride on striatal perfusion

We first tested our regional hypotheses within-subject in the bilateral putamen and caudate, using linear mixed-effects models of regional perfusion corrected for global CBF, with drug administration order as a covariate of no interest. One-week exposure to amisulpride increased perfusion relative to placebo in both the putamen (t = 5.26, FDR-corrected p = 0.0001, Cohen’s d_z = 1.18) and the caudate (t = 4.25, FDR-corrected p = 0.0004, Cohen’s d_z = 0.95), corresponding to increases of 7.0% and 7.1% over placebo regional perfusion in the putamen and caudate, respectively (Figure 1a). To localize these effects without anatomical constraints, we then repeated the comparison voxel-wise using the same covariates, which confirmed a significant bilateral increase in the caudate and putamen in the amisulpride>placebo contrast; no cluster survived in the reverse contrast (Figure 1b). Complete statistics and local maxima of the voxel-wise analysis are reported in the SI Appendix, Table S1. The regional, global-corrected measure was taken forward to the PK/PD analysis.

**Figure 1.**
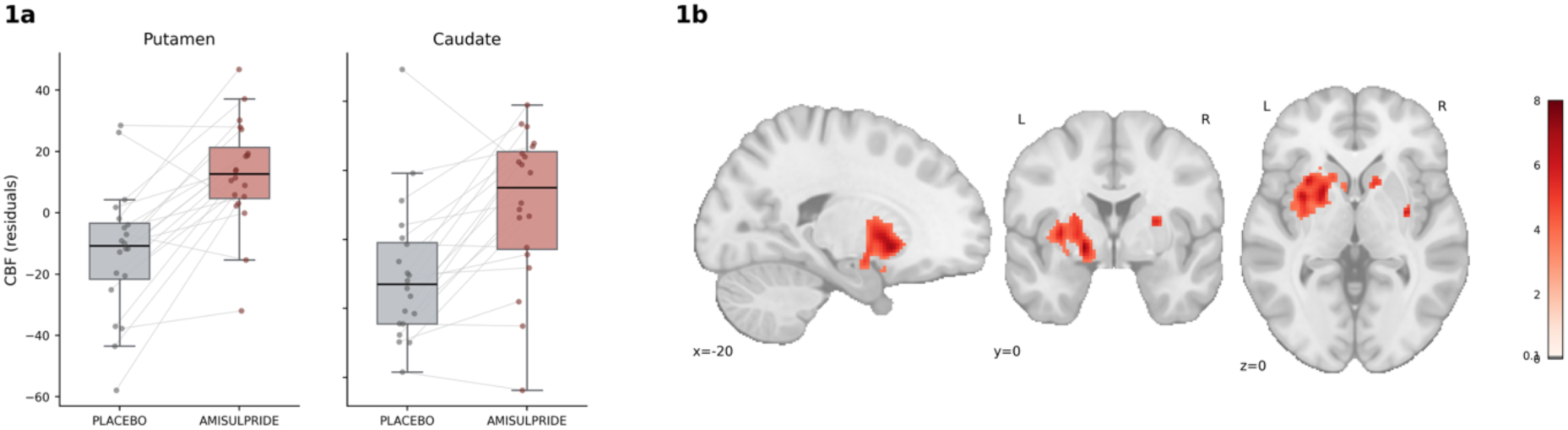
Effects of D₂ receptor blockade with amisulpride on striatal perfusion. Regional cerebral blood flow (CBF) residuals extracted from bilateral putamen and caudate show significantly increased perfusion after one week of amisulpride administration compared with placebo. Boxes represent interquartile ranges; individual participants are connected by gray lines (1a). Brain section showing significant voxel-wise bilateral increases in CBF within the caudate and putamen (1b). The color bar indicates *t*-values.

### Relationship between plasma amisulpride levels, D_2_R occupancy, and striatal perfusion

To examine whether amisulpride-induced changes in CBF were associated with inter-individual variability in plasma drug concentrations and D_2_R occupancy, we implemented a pharmacokinetic/pharmacodynamic (PK/PD) modeling framework that was structured into three steps: i) pharmacokinetic modeling, in which PK data were compared with a literature-based one-compartment model; ii) receptor occupancy modeling, to estimate individual D_2_R occupancy based on plasma concentrations, with *EC*_50_ parameters derived from PET data; iii) neurovascular coupling modeling, in which a nonlinear model fitted predicted D_2_R occupancy to regional CBF changes.

The mean (± SD) drug plasma concentration was 291 (± 187) ng/mL. No significant sex differences or associations with age and body weight were found (all p > 0.15). The pharmacokinetic model correctly predicted the kinetics of amisulpride after repeated doses, with concentrations in line with previous reports (29–31). Most subjects fell within the simulated concentration curves, indicating that the data were consistent with the plasma concentrations measured in previous studies (SI Appendix, Fig. S2).

The receptor occupancy model returned a half-maximal effective concentration (*EC*_50_) value of 182.1 ng/mL for the putamen and 117.7 ng/mL for the caudate, which aligns with previous findings (28, 32). Among the 18 participants whose corrected plasma concentrations fell within the simulated range, simulated receptor occupancy ranged from 11.6 to 67.7% for the putamen and from 16.9 to 76.5% for the caudate (mean ± SD 46.8 ± 14.3% and 56.8 ± 14.9%, respectively; SI Appendix, Figs. S3 and S4). Figure 2 shows the results of the neurovascular coupling model linking amisulpride D_2_R occupancy with CBF changes in the putamen and the caudate, fitted in the 15 participants with both plasma concentration and regional CBF change. The model fitted CBF variation in both putamen (F = 19.2, *p* < 0.001) and caudate (F = 8.25, *p* < 0.01). The exponent *b* of the power law model was 1.66 and 1.82 for the putamen and the caudate, respectively, and both were in line with previous preclinical findings in primates (24). Taken together, these results indicate that preclinical models of striatal perfusion-receptor occupancy relationships in primates (24) can be translated to humans.

**Figure 2.**
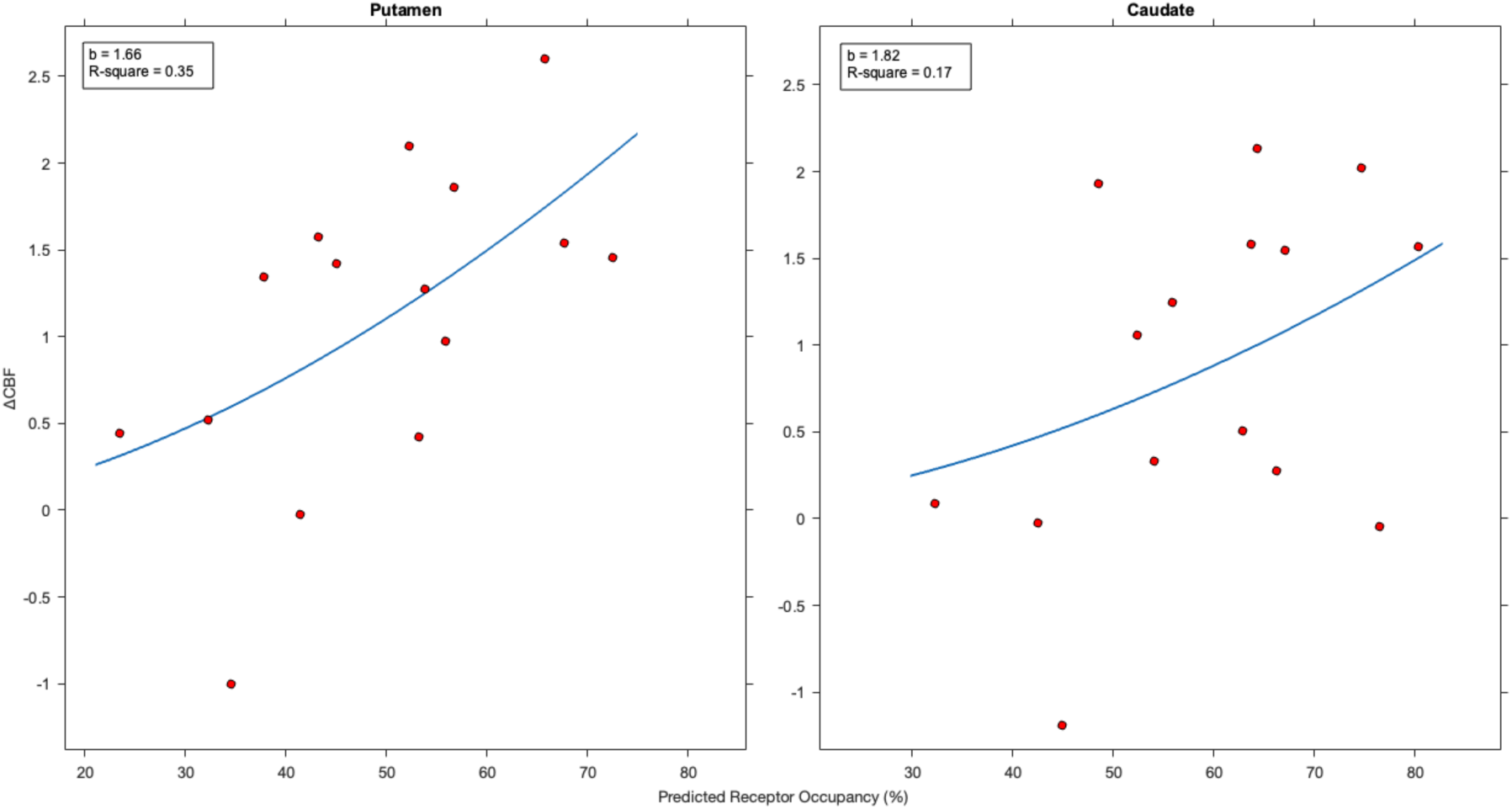
Relationship between D₂ receptor occupancy and changes in regional cerebral blood flow (ΔCBF) following amisulpride administration. The plots show the neurovascular coupling model linking predicted D₂R occupancy with ΔCBF in the putamen (left) and caudate (right). The fitted curves represent power-law relationships between receptor occupancy and perfusion change consistent with preclinical evidence in primates showing similar scaling exponents (24).

### Effect of D_2_R blockade with amisulpride on cortico-striatal connectivity

Amisulpride altered functional connectivity of the putamen but not of the caudate (Figure 3a). Under amisulpride, putamen-seed functional connectivity was reduced relative to placebo in a left-hemisphere cluster (414 voxels) centered on the ventral precentral gyrus (premotor cortex, BA6/BA44), at the margin of the primary motor cortex (peak *t* = 6.57 at MNI −48, 2, 26; TFCE-corrected *p* < 0.05), with a smaller cluster (7 voxels) located more ventrally (peak MNI −38, −8, 0). No cluster survived the opposite contrast. For the caudate seed, no significant cortical clusters emerged in either contrast (SI Appendix, Table S2).

**Figure 3.**
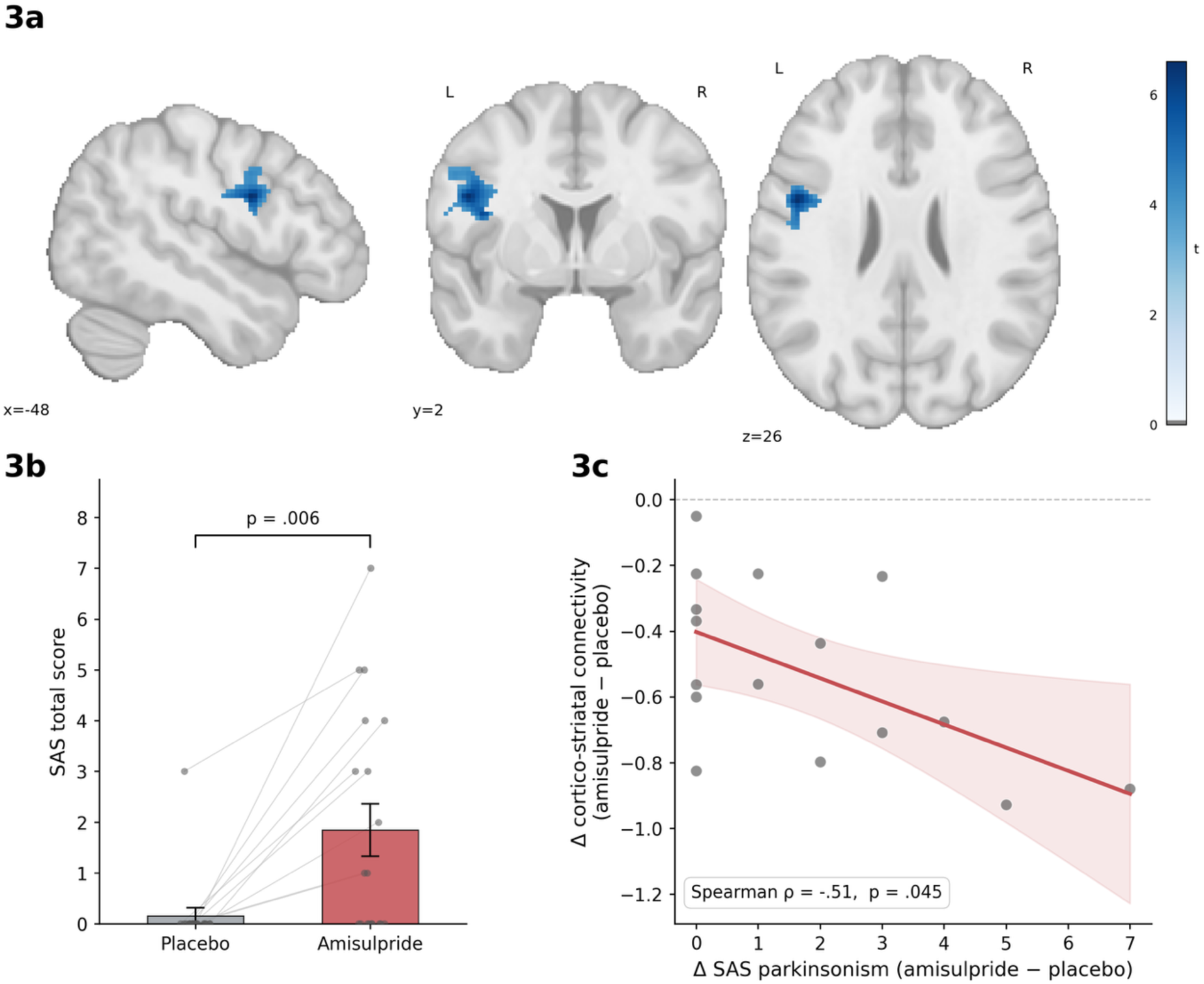
**(3a)** Functional connectivity is reduced by amisulpride, relative to placebo, between the putamen and a left-hemisphere cluster centered on the ventral precentral/premotor cortex (peak *t* = 6.57, MNI −48, 2, 26; TFCE-corrected *p* < 0.05). Color bar = *t statistic*. Slices at *x* = −48, *y* = 2, *z* = 26 (L = left, R = right). **(3b)** Total Simpson-Angus Scale (SAS) scores under placebo and amisulpride (mean ± SEM; gray lines and dots show individual participants; *n* = 19). Amisulpride significantly increased total SAS scores, consistent with parkinsonian motor dysfunction (Wilcoxon signed-rank, *W* = 55, *p* = 0.006, *r* = 0.63). **(3c)** Across participants (*n* = 16), greater amisulpride-related reduction in cluster connectivity was associated with a greater increase in SAS scores (amisulpride−placebo Spearman ρ = −0.51, *p* = 0.045. Shaded band = 95% CI of the least-squares fit, shown for visualization only); indicating lower cortical motor-putamen connectivity is associated with the induction of parkinsonian motor impairments.

### Motor effects of D_2_R blockade with amisulpride

A Wilcoxon signed-rank test revealed significantly higher total SAS scores under amisulpride than under placebo (W = 55, *p* = 0.006, n = 19, Figure 3b). This increase was driven entirely by the motor items of the scale.

### Association between cortical-striatal uncoupling and EPSs

We found that drug-induced reductions in connectivity between the putamen and the motor cortex were associated with larger increases in SAS scores (motor dysfunction; Spearman ρ = −0.51, *p* = 0.045, n = 16; Figure 3c). As no significant cluster emerged for the caudate seed, this association could only be tested for the putamen, consistent with a putamen-specific effect. A mediation analysis provided no evidence that connectivity mediated an effect of striatal perfusion on motor dysfunction: the indirect effect was negligible (a×b = −0.01, 95% CI [−0.06, 0.01], *p* = 0.35), and putamen CBF change was unrelated to both connectivity (*a*: *p* = 0.41) and SAS (total effect *c*: *p* = 0.36). Only the connectivity→motor dysfunction path was significant (*b* = −4.30, *p* = 0.038) (SI Appendix, Fig. S5).

## Discussion

Our study demonstrated that seven days of D_2_R blockade leads to functional alterations within the striatum, characterized by increased CBF in both the putamen and the caudate, and reduced functional connectivity between the putamen and the motor cortex. We also show that these perfusion changes are associated with individual differences in D_2_R occupancy, suggesting a D_2_R-occupancy-dependent neurovascular coupling mechanism (23, 25). A greater reduction in motor-putamen functional connectivity correlated with greater severity of parkinsonian motor impairments. These findings extend prior animal studies showing that inhibition of D_2_R modulates local brain perfusion (23) and other aspects of brain function and structure (33–36), and, for the first time in humans, demonstrate that D_2_R antagonism alters motor cortical-putamen coupling and that this relates to parkinsonian motor dysfunction.

Changes in CBF may result from alterations in neuronal activity, vascular reactivity, and/or endothelial responses (37). D_2_R blockade alters striatal neuronal activity through at least two established routes. First, D_2_R blockade alters the excitability of medium spiny neurons and the functional balance of basal ganglia circuitry in rodents (7, 8), shifting striatal signaling towards increased D_1_R-mediated excitation (6). Second, D_2_R blockade increases the activity of striatal cholinergic interneurons, a mechanism shown to be required for antipsychotic-induced parkinsonism in preclinical models (38). Both postsynaptic D_2_R blockade and antagonism of presynaptic D_2_R auto-receptors can additionally increase dopamine release and metabolic demand, further amplifying striatal activity (23, 39, 40). That postsynaptic blockade predominated at this dose is supported by the emergence of parkinsonian motor signs, which are not expected under a predominantly pro-dopaminergic action, and by simulated occupancies reaching 68% in the putamen and 77% in the caudate. As neuronal activity constitutes the largest energy expenditure in the brain and drives changes in blood flow (41, 42), the perfusion changes we observe are therefore likely to reflect these alterations in striatal neuronal activity. D_2_R are predominantly expressed in indirect pathway MSNs, where blockade reduces dopaminergic inhibition, potentially disrupting the functional integration with cortical motor areas (8, 38), consistent with our findings that D_2_R blockade reduces cortical motor-putamen coupling. Sustained blockade of D_2_R could also alter neuronal plasticity (7, 43), although structural MRI evidence does not support this, at least over seven days (36). Studies of D_2_R blocking antipsychotics in people with schizophrenia have not consistently reported altered connectivity specifically within motor-striatal circuits (14, 15). This difference from our findings could be due to the dopaminergic system being altered in schizophrenia (44–47). Our findings have implications for understanding the normal control of motor function and the mechanisms underlying movement disorders by identifying a critical role for D_2_R and cortical motor-putamen circuits in motor function. Of note, while the amisulpride-induced increase in SAS total score was statistically significant (mean = 1.84, SD = 2.24), mean total scores under amisulpride remained below the conventional threshold used to define treatment-emergent parkinsonism (total score >3) (48, 49). However, when examined at the individual level, 5 of 19 participants (26.3%) exceeded this clinical cut-off under amisulpride; indicating a significant subset of participants experienced clinically relevant extrapyramidal motor dysfunction, consistent with the known inter-individual variability in D_2_R-mediated motor side effects. Our results also have implications for the tens of millions of people who take D_2_R antagonists regularly by showing that clinically significant motor impairments can be induced within days. Identifying a mechanism underlying the induction of motor side-effects could help develop treatments for movement disorders and antipsychotic medicines that do not alter this circuit.

In sum, we provide the first in vivo evidence in humans that sustained D₂R blockade increases striatal perfusion as a monotonic function of D₂R occupancy, and that the accompanying reduction in cortical motor-putamen connectivity tracks the severity of parkinsonian motor dysfunction, providing evidence for a key role of cortical-putamen circuits in motor function. Together, these results highlight the key role of D_2_R in regulating cortico-striatal circuits and motor function.

## Materials and Methods

### Study design

The study was approved by the London-West London and GTAC NHS Research Ethics Committee (Ethics Committee Reference Number: 18/LO/1044). All subjects provided written informed consent before participation. The study was conducted in accordance with the Declaration of Helsinki.

A randomized, double-blind, placebo-controlled, crossover study design was adopted. Participants were randomized to receive either amisulpride for 1 week and placebo for 1 week in a randomized order (Fig. S1). Blinding was achieved by over-encapsulation of amisulpride and placebo tablets with identical capsules, so the placebo and amisulpride were indistinguishable. A washout period of at least 10 days (>5 half-lives of the drug/active metabolites; amisulpride half-life = 12 hours) was used between sessions to minimize carryover effects. To improve drug tolerability, participants were instructed to take the pills at night, approximately 30 minutes before going to sleep. To further promote drug tolerability, doses were gradually titrated: on the first day, 200mg; on the second day, 300mg; and on the third to seventh days, 400mg. For each day, the number of pills taken by participants was the same for both the amisulpride and placebo arms to maintain blinding.

Participants attended a screening visit during which informed consent was obtained and eligibility criteria were assessed. The screening included a 12-lead ECG, vital sign monitoring, full clinical examination, laboratory tests, urine drug screening, and pregnancy testing. These assessments were repeated at Baseline, Follow-up 1 (FU1), and Follow-up 2 (FU2) visits. At Baseline, all participants received MRI brain imaging, and a random subsample also underwent [¹¹C]-PHNO PET imaging. MRI and PET scans (if applicable) were conducted on the same day. Following imaging, participants underwent clinical evaluation, including assessment of extrapyramidal motor dysfunction using the Simpson-Angus Scale (SAS) (50, 51). The SAS was administered in full, including the salivation item; as no participant scored on this item in either condition, the observed increase in SAS total score was driven entirely by the motor items of the scale. Clinical raters were blinded to PET allocation. All participants consented to the possibility of PET imaging which was performed in a randomly selected subset of the participants randomized to receive amisulpride in the first treatment period, so that the post-amisulpride PET scan always corresponded to the FU1 visit. Drug administration order was included as a nuisance covariate in statistical models. On Day 1, participants received the first dose of study medication, were monitored for approximately 3 hours, and were provided with the remaining six days of treatment to continue at home. On the morning following the final dose (FU1), participants underwent MRI (all), [¹¹C]-PHNO PET (if allocated), and blood sampling for amisulpride plasma levels, followed by SAS evaluation and other clinical assessments. After a washout period of at least 10 days, participants crossed over to receive the alternate treatment for another 7 days. Procedures were identical to those of the first treatment period. The morning after the final dose (FU2), participants completed an MRI, an amisulpride plasma level measurement, and a SAS evaluation. Imaging sessions were conducted at consistent times across visits when feasible.

### Participants

Thirty-seven participants passed screening procedures, were enrolled in the study, and received the first dose of either amisulpride or placebo. Inclusion and exclusion criteria are detailed in the SI Appendix. All participants provided valid and written informed consent to participate in the study.

Seven participants dropped out after enrolment and dosing. All but one participant who dropped out from the study had adverse events (AEs) possibly/probably related to drug administration. All but 7 participants who completed the study had AEs possibly/probably related to drug administration. All AEs were mild to moderate, followed up, and resolved without interventions. No serious AEs were reported.

Five participants had no detectable amisulpride plasma levels at the end of the amisulpride dosing period and, therefore, were excluded from all analyses due to non-adherence. For each imaging modality, some subjects were excluded because of corrupted or artifactual acquisitions or because of protocol unavailability. Pseudo-continuous arterial spin labeling (ASL) was not acquired for 4 subjects because of protocol unavailability (the scanner manufacturer discontinued the protocol), and one further participant was excluded because of major acquisition artifact, so CBF analysis was performed in a subsample of 20 participants (11 females, mean age ± SD= 27.3 ± 8.5 years). Multi-echo resting-state fMRI was not acquired for 5 participants because of protocol unavailability. One participant was discarded from the resting-state dataset because of highly artifactual acquisition (signal drop in the frontal lobe) and three participants were excluded from the connectivity analyses for excessive in-scanner head motion (mean FD > 0.3 mm in at least one session). Therefore, resting-state analyses were performed in a subsample of 16 participants (11 females, age range: 19-56 years, mean: 27.7 years, SD ± 8.8 years). The framewise displacement criterion was applied to the functional imaging analyses only; clinical ratings were therefore analyzed in all 19 participants with complete clinical and imaging data. Finally, complete baseline and follow-up [^11^C]-PHNO scans were acquired in 4 participants who also had completed MRI sessions and detectable amisulpride plasma levels (1 female, age range: 22-56 years, mean: 31.5 years, SD ± 16.4 years).

### MRI acquisition and preprocessing

#### MRI acquisition

The MRI protocol included the acquisition of three sequences: the MP2RAGE sequence to derive T1-weighted images for registration purposes, an Arterial Spin Labeling protocol to derive CBF maps, and a multi-echo resting-state fMRI sequence to generate functional connectivity maps. MRI acquisition parameters are detailed in the SI Appendix.

#### MRI preprocessing

A study-specific template representing the average T1-weighted anatomical image across subjects was built using baseline structural scans and Advanced Normalization Tools (ANTs, version 2.1.0) (52). This template has been used to improve the co-registration of CBF and resting-state fMRI images to MNI space.

Quantified CBF maps for each subject and session were skull-stripped with optiBET (53), co-registered to their corresponding baseline structural scan, normalized to the study-specific T1-weighted template and subsequently warped to standard MNI space, and resampled to a 2 mm isotropic resolution using ANTs (52). Finally, CBF images were spatially smoothed using a 6 mm FWHM Gaussian kernel.

For resting state fMRI data, first, framewise displacement (FD) was calculated (54) for each participant and session on the first echo. Subjects with at least one session with mean FD > 0.3 mm across volumes were discarded from subsequent analyses. The Analysis of Functional NeuroImages (AFNI) software (afni_proc.py, version 21.3.04) (55) and the TE-Dependent ANAlysis (*tedana*) (version 0.0.10, https://doi.org/10.5281/zenodo.4725985) Python library were used to pre-process resting-state multi-echo fMRI data (56, 57). First, time series de-spiking, slice time correction and volume re-alignment were performed for each session. After these steps data entered the *tedana* workflow where they were optimally combined (OC) (i.e., signal across echoes were combined using a weighted average) (56), and de-noised to remove motion artifacts and other non-BOLD sources of noise. Briefly, Principal Component Analysis (PCA) was used to reduce the data dimensionality of the OC data by decomposing it into component maps and time series. Next, the dimensionally reduced and optimally combined data entered a TE-dependent ICA to identify and remove TE-independent (i.e., non-BOLD components). The independent component time series were fit to the pre-processed time series from each of the three echoes to generate ICA weights for each echo. These weights were then fitted to the linear TE-dependence and TE-independence models to generate F-statistics and component-level κ and ρ values, respectively, indicating BOLD and non-BOLD weightings. The κ and ρ metrics were then used to identify non-BOLD-like components, which were regressed from the optimally combined dataset as noise regressors to produce a denoised dataset (56, 58). WM and CSF masks were obtained from the segmentation of each participant’s baseline T1-weighted structural image and thresholded at 0.9, with the WM mask additionally eroded to minimize partial volume effects. For all sessions, both masks were co-registered to each individual’s functional volumes to extract the mean WM and CSF signals, which were regressed from the denoised datasets. Data were then temporally filtered with a high-pass temporal filter with a cut-off frequency of 0.005 Hz, co-registered to the baseline T1-weighted structural scan, normalized to the study-specific template, resampled to an isotropic resolution of 2mm and warped to standard MNI-152 space. Finally, images were spatially smoothed using a 6 mm FWHM Gaussian kernel.

### MRI analysis

#### CBF maps

Both ROI-based and voxel-wise analyses were performed on CBF images. Global CBF was computed within the gray matter and mean regional CBF was extracted from the bilateral caudate and putamen. Regional perfusion was analyzed in two steps. First, CBF in each ROI was residualized against session-specific global CBF using linear regression, to isolate regional perfusion independent of global effects (59, 60). Second, these residuals were entered into linear mixed-effects models (i.e., one per ROI) with condition (amisulpride vs placebo) as the fixed effect of interest, drug administration order (active-first or placebo-first) as a covariate of no interest, and by-subject random intercepts to account for the repeated-measures design. The *p*-value for the fixed effect of condition was corrected across the two ROIs using the Benjamini-Hochberg false discovery rate (FDR). Models were fitted in R (version 4.3.1) with the *lme4*, *lmerTest*, and *tidyverse* packages.

A voxel-wise non-parametric paired t-test with ‘order’ (i.e., amisulpride-first or placebo-first) and global CBF as a covariate of no interest was performed for CBF maps in FSL (version 5.0.11) ‘randomise’ (61) with Threshold-Free Cluster Enhancement (TFCE) correction and 5000 permutations (62). Both amisulpride>placebo and amisulpride<placebo contrasts were tested.

#### Functional connectivity

To investigate the effects of D_2_R blockade on cortico-striatal functional connectivity, we performed a seed-based FC analysis in the resting-state fMRI sample using the two-step multiple regression analysis (also known as *dual regression)* as implemented in FSL (63, 64). Two ROIs were used as seeds: bilateral putamen and caudate as defined by the Harvard-Oxford subcortical atlas. Briefly, binarized masks of the two striatal subdivisions were used in the first step of a two-step multiple regression analysis as spatial regressors to fit BOLD fluctuations across voxels in resting-state fMRI to the dominant fluctuation in each striatal map. In the second step, the subject-specific time series estimated in the first step were used as temporal regressors in a second multiple regression analysis to estimate the subject-specific FC spatial maps for both amisulpride and placebo sessions. For each seed, the group-level FC images, derived by averaging the FC maps across subjects and sessions, were first visually inspected to check whether the analysis produced the expected FC patterns (65). Two separate paired t-tests (i.e., one for each striatal subdivision), were performed using FSL ‘randomise’ (61) with TFCE correction and 5000 permutations (62). Order and mean framewise displacement (FD) were used in the tests as a covariate of no interest and both amisulpride>placebo and amisulpride<placebo contrast were tested for each seed. Voxel-wise analyses were restricted to a gray-matter mask comprising the cortex and subcortical nuclei, excluding the midbrain and cerebellum. To test the association between the significant FC changes and EPS the raw signal was extracted from the significant clusters in the resting state fMRI analysis, using the *fslmeants* function. The mean connectivity of the resulting significant cluster was extracted per participant and condition, and its drug-induced change was tested for association with drug-induced change in SAS using a Spearman rank correlation. Statistical analyses were conducted in R (version 4.3.1; package stats).

### PET acquisition and quantification

PET images were acquired using a Siemens Biograph HiRez XVI PET scanner (Siemens Healthcare, Erlangen, Germany). A low-dose computed tomography scan was first obtained for attenuation and model-based scatter correction, followed by the injection of a single intravenous bolus of 0.020–0.029 μg/kg [¹¹C]-PHNO. Dynamic emission data were acquired continuously for 90 minutes following radiotracer administration. The dynamic images were reconstructed using a filtered back-projection algorithm into 31 frames (8×15s, 3×60s, 5×120s, 15×300s) with a 128 matrix, a zoom of 2.6, and a transaxial Gaussian filter of 5 mm.

PET images were analyzed using MATLAB version 2015b and an automated processing pipeline implemented in MIAKAT (release 4.2.6) (66). The ICBM152 high-resolution structural MRI template in MNI space was non-linearly warped to each participant’s high-resolution T1-weighted MRI using SPM12. The resulting deformation parameters were applied to the Martinez striatal atlas, which defines the anatomical boundaries of the limbic (ventral), associative, and sensorimotor striatal regions of interest (ROIs) in MNI space (67, 68), and to the cerebellar ROI defined by Tziortzi et al. (69), which served as the reference region. These deformation fields were then used to bring the ROIs into each participant’s native MRI space. The MRIs were subsequently downsampled to match the PET resolution (2 mm isotropic). A frame-by-frame registration process was used to correct motion in the dynamic PET images using a single reference frame. Individual averaged PET images were co-registered to each subject’s MRI via rigid body transformation. Regional time activity curves (TACs) were extracted by applying individual parcellations to the motion-corrected dynamic images.

Our primary outcome measure was the non-displaceable binding potential (BP_ND_) of [¹¹C]-PHNO, estimated using kinetic modeling with the simplified reference tissue model (70, 71), with the whole cerebellum used as the reference region, which has negligible D_2/3_R receptor availability (69) and minimal dopaminergic innervation (67, 72). For each participant, we quantified the magnitude of amisulpride-induced dopamine D_2_R blockade (i.e., D_2_R occupancy) bilaterally in each striatal sub-region. This was calculated as the percentage reduction in BP_ND_ from the baseline to the post-amisulpride condition. Although [¹¹C]-(+)-PHNO has preferential affinity for D_3_ over D_2_ receptors, the D_3_R contribution to the PHNO signal is negligible in the dorsal caudate and putamen, where D_2_R receptors greatly outnumber D_3_R receptors (69). Occupancy estimates in these regions are therefore interpreted as reflecting D_2_R blockade.

### PK/PD analysis

To examine whether amisulpride-induced changes in CBF were associated with inter-individual variability in plasma drug concentrations and D_2_R occupancy, we implemented a pharmacokinetic/pharmacodynamic (PK/PD) modeling framework. This approach was adapted from previously validated preclinical models in rhesus macaques (24) to quantitatively link amisulpride plasma levels, D_2_R occupancy, and CBF alterations. The PK/PD framework was structured into three main components, described in detail below.

#### Pharmacokinetic modeling

Amisulpride plasma concentrations were obtained on a single occasion per participant using a sparse PK sampling approach. Due to the limited sampling, it was not feasible to develop or estimate a full PK model from the data. However, the pharmacokinetic profile of amisulpride has been well characterized in the literature using a one-compartment open model with first-order absorption and elimination (73, 74) (further details and equations available in SI Appendix).

Based on these established models, a one-compartment model was implemented using the SimBiology® toolbox in MATLAB. Given the single-sample design, individual PK parameters could not be estimated directly. Therefore, we relied on parameter values reported in previous studies that used amisulpride doses comparable to those administered in the current study (73, 74). A broad range of published parameter values was used for simulation to account for known inter-individual variability in amisulpride plasma concentrations. The model simulated a repeated-dose administration regimen, with oral dosing every 24 hours for seven consecutive days. The dosing schedule consisted of 200 mg on day one, 300 mg on day two, and 400 mg daily from day three through day seven.

#### Receptor occupancy modeling

The classical Hill equation modeled the relationship between amisulpride plasma concentrations and D_2_R occupancy. This direct pharmacodynamic model assumes rapid equilibrium of the free drug between plasma, brain tissue, and receptor binding sites (further details and equations available in SI Appendix). PET receptor occupancy data were available for a subset of four participants. For these individuals, the model was first used to estimate the population-level EC_50_ parameters, representing the plasma concentration required to achieve half-maximal receptor occupancy, for the caudate and putamen ROIs. This estimation was based on the measured D_2_R occupancy values and corresponding plasma concentrations during the PET scan. Following parameter estimation, the model was then applied to predict receptor occupancy in the remaining participants who did not undergo PET imaging. In these cases, measured plasma drug concentrations were used as inputs, allowing the model to estimate regional D_2_R occupancy (caudate and putamen) for each individual.

#### Neurovascular coupling modeling

Preclinical studies (23, 24) have demonstrated that changes in cerebral blood volume (CBV) following D_2_R blockade can be quantitatively linked to receptor occupancy. Building on this approach, we adapted the model to investigate the relationship between amisulpride-induced receptor occupancy and CBF changes in humans. Specifically, we modified the original CBV-based framework to focus on relative changes in regional CBF instead. CBF values were normalized to isolate drug-specific effects by regressing out global gray matter CBF as in previous publications (75–77). We tested the assumption that these changes reflect alterations in D_2_R occupancy due to amisulpride administration.

To bridge the relationship between CBV and CBF, we relied on the well-established power-law relationship, whereby CBV is proportional to CBF raised to a fractional exponent (78, 79). This transformation enabled us to derive a model expressing CBF changes as a nonlinear function of receptor occupancy. In this formulation, a scaling parameter captured the influence of neurovascular coupling, receptor density, and basal dopamine occupancy, while an exponent reflected the inverse of Grubb’s parameter (further details and equations available in SI Appendix). The resulting model was applied to estimate the relationship between amisulpride-induced D_2_R occupancy and relative CBF changes in bilateral caudate and putamen ROIs.

### Motor dysfunction analysis

We performed a pairwise comparison of total SAS scores between the amisulpride and placebo conditions to assess the drug effect on motor function; a Wilcoxon signed-rank test was applied to compare conditions. To test whether the drug-induced change in putamen–premotor connectivity mediated the relationship between striatal perfusion and parkinsonism, we fitted a mediation model with the amisulpride minus-placebo change in putamen CBF as the predictor, the change in cluster connectivity as the mediator, and the change in SAS score as the outcome (n = 16). The indirect (mediated) effect was estimated as the product of the predictor→mediator (*a*) and mediator→outcome (*b*) paths, with 95% confidence intervals obtained from 5,000 bootstrap resamples. Analyses used the *mediation* package in R (SI Appendix).

## Acknowledgments

We thank all the participants who volunteered for this study. Generative AI (Anthropic Claude) was used to assist with code generation and with English language editing and proofreading. All analyses were run and verified by the authors, who are responsible for the code, results, interpretations and conclusions reported here.

## Author contributions

Conceptualization: PS, TRM, MAM, ODH Methodology: PS, OD, BS, MV, MS, MBW, MAM, ODH

Investigation: PS, MO, UZ, TW, EO, GEC, VF

Visualization: PS, MO, UZ, MV, MS, MBW, RM, MAM, TRM, ODH

Funding acquisition: ODH

Project administration: TRM, ODH Supervision: RM, MAM, TRM, ODH Writing – original draft: PS, ODH

Writing – review & editing: PS, MO, MV, MS, UZ, OD, TW, EO, GEC, VF, BS, MBW, RM, MAM, TRM, ODH

## Data and materials availability

All analysis and figure-generation code is openly available at https://doi.org/10.18742/35003023. Individual-level imaging and plasma data cannot be made publicly available, because public release of potentially identifiable imaging data is not permitted under the conditions of the study’s ethical approval (NHS REC 18/LO/1044) and the consent provided by participants. De-identified derived data supporting the analyses reported here are available from the corresponding author on reasonable request.

