## Supplemental Information for "Causal evidence for cortico-striatal circuits underlying motor function in humans"

*Correspondence: pierluigi.selvaggi@kcl.ac.uk, oliver.howes@kcl.ac.uk


**This PDF file includes:**

Supplementary text
Figs. S1 to S5
Tables S1 to S2
SI References

### Supporting Information Text

#### Participants inclusion and exclusion criteria

Healthy male and female participants were recruited through King’s College London Research Volunteer Recruitment Circular e-mail and online platforms. Inclusion criteria were: i) age 18-65 years old; ii) no diagnosis of Parkinson, Huntington or any movement disorder (excluding tics); iii) no diagnosis of schizophrenia, schizophreniform or any psychotic disorder; iv) sufficient understanding of the nature of the study and any hazards of participating in it; v) ability to communicate satisfactorily with the investigator and to participate in, and comply with the requirements of, the entire study; vi) willingness to give written consent to participate after reading the information and consent form, and after having the opportunity to discuss the study with the investigator or their delegate; vii) capacity to provide informed consent, as judged by an investigator. Exclusion criteria were: i) history of significant neurological disorder (including significant head trauma or significant loss of consciousness, Parkinson’s disease, epilepsy, dementia, Huntington’s or other disorder that may be sensitive to dopamine modulation) or significant medical disorder; ii) family history of schizophrenia or psychotic disorders; iii) any absolute contraindications to dopamine agonists or antagonists; iv) previous significant use of dopamine agonists or antagonists; v) any absolute contraindications to MRI imaging studies, including, but not limited to, the presence of an implanted electronic device (such as cardiac pacemaker) or presence of metal implants; vi) pregnancy and/or breast-feeding; vii) substance dependence/abuse other than to cigarettes and caffeine; viii) suicide risk or other significant safety risk as judged by the participant’s or study physician; ix) participation in a clinical study of unlicensed medicines within the previous 30 days; x) clinically relevant abnormal findings at the screening assessment as judged significant by the principal investigator; xi) presence of other acute or chronic illness or history of chronic illness sufficient to invalidate the volunteer’s participation in the study or make it unnecessarily hazardous and judged significant by the principal investigator; xii) likelihood that the subject will not comply with study requirements; xiii) objection by a General Practitioner, or another doctor responsible for their treatment, to the volunteer entering study. All participants provided valid and written informed consent to participate in the study. The study was approved by the West London & GTAC Research Ethics committee (Ethics Committee Reference Number: 18/LO/1044).

#### MRI acquisition

The MP2RAGE sequence was used to derive T1-weighted and quantitative T1 maps. Briefly, the MP2RAGE sequence is a refinement of the MPRAGE sequence that combines two MPRAGE acquisitions, interleaved at different inversion times (TI), and creates a homogeneous T1-weighted contrast with an intrinsic correction of $B_1$ inhomogeneities and reduced residual proton density and T2* weighting. From the MP2RAGE sequence also T1 relaxation times can be derived to build quantitative T1 maps which have been shown to have high within- and between-subjects reproducibility (1). The following acquisition parameters were used: voxel size: $1mm^3$, slice thickness: 1mm, FOV: 256mm, matrix: 256x256, TR: 5000 ms, TE: 2.98 ms, flip angle 1: 4 deg, flip angle 2: 5 deg, TI 1: 707 ms, TI 2: 2500 ms. No fat or water suppression was implemented.

Measurement of regional CBF was carried out using a 3D pseudo-continuous ASL (3D-PCASL) sequence and the following parameters: labeling duration: 1800 ms, post-labeling delay: 1800 ms, FOV: 220 mm, TR: 4000 ms, TE: 13.32 ms, slice thickness: 3 mm, acquired in-plane resolution 3.4 x 3.4 mm interpolated to 1.7 x 1.7 mm, acquisition time: 4 min 42 s. Control and label images were acquired in an interleaved fashion and averaged to derive a perfusion-weighted difference image. The sequence included background and fat suppression for optimal reduction of the static tissue signal. The sequence also included a perfusion calibration (M0) scan with TR= 5000ms to compute the CBF map in standard physiological units (ml blood/100 g tissue/min) (2, 3).

Resting state functional MRI data were obtained at rest in all sessions using a multi-echo echo-planar imaging (EPI) sequence. Briefly this acquisition method consists in acquiring fMRI data at multiple echo times (TE) for each volume. The method takes advantage of the dependence of the BOLD signal with TE to separate BOLD-like components (which according to the neurovascular coupling model reflect neuronal activity) from non-BOLD-like ones (which are likely artifactual components related to movement, field inhomogeneity, cardiac and respiratory pulse, etc.) (4). Resting state fMRI using multi-echo acquisitions have shown several advantages as compared with standard single-echo acquisitions, including SNR increase due to the combination of echoes, better signal recovery in brain areas typically affected by signal drop-out and access to denoising strategies which outperform standard denoising techniques typically used in single-echo acquisitions (5, 6). The following acquisition parameters were used: TR: 2570 ms, TE1: 15 ms, TE2: 27.6 ms, TE3: 40.1 ms, resolution: 1.7 x 1.7 x 3 mm, slice thickness: 3 mm, 42 slices, 206 volumes, flip-angle: 90 degrees, FOV: 220 mm.

#### PK/PD modeling

To investigate whether changes in CBF induced by amisulpride were associated with inter-individual differences in amisulpride plasma levels and $D_2R$ occupancy, a PK/PD framework was implemented. This framework followed preclinical models in rhesus macaques (7) and aimed to quantitatively link amisulpride plasma levels, $D_2R$ blockade, and CBF changes. The PK/PD framework is divided into three major steps: i) PK modeling, ii) receptor occupancy modeling, iii) neurovascular coupling modeling.

##### *PK modeling*

Since only one PK sample per session was collected in this study, it was not possible to fully characterize a PK model based on the available data. Amisulpride pharmacokinetic properties have been well described using a one-compartment open model with first-order absorption and elimination (8, 9):

$$C_p(t) = \frac{Dose \cdot k_a}{V/F \cdot (k_a - CL/V)} \cdot \left( e^{-\frac{CL}{V} \cdot t} - e^{-k_a \cdot t} \right)$$

where $Dose$ is the amount of drug taken, $F$ the bioavailability, $V/F$ $(L)$ the apparent central volume, $k_a$ $(1/h)$ the absorption rate constant, $CL/V$ $(1/h)$ the elimination constant rate defined as the ratio between oral clearance $CL/F$ $(L/h)$ and the apparent central volume. To model the pharmacokinetic of amisulpride after a repeated dose administration, model parameters taken from previous studies conducted using amisulpride doses comparable with the one in our study were used (8, 9). The chosen range of parameter values was wide enough to accommodate the high variabilities in plasma concentration between subjects, as suggested by the literature. The simulation was implemented to model a repeated dose administration, with an oral administration every 24 hour for seven days. With a dose of 200mg for the first day, 300 mg for the second day and 400 from the third to the seventh day as per study design. In the 23 participants for whom the sampling time relative to the last dose could be determined, the mean (± SD) measured drug plasma concentration was 291 ± 187 ng/mL. A t-test revealed no statistically significant difference ($p = 0.16$) in plasma concentration between females and males, even though females (343 ± 229) showed a numerically higher plasma concentration than males (234 ± 114). The average (± SD) body weight was 71 ± 14 kg. Spearman's rank correlation revealed no significant correlation between plasma concentration and either weight or age (both $p > 0.39$). The pharmacokinetic simulation results showed that the model correctly predicted the kinetics of amisulpride following repeated dosing (10, 11). Specifically, our simulation reproduced the amisulpride kinetic profile described in the literature, with a T_max and half-life consistent with previously reported values. Moreover, steady-state concentration was correctly achieved after 5 half-lives, with minimal drug accumulation. Most subjects fell within the simulated concentration curves, indicating that our data were consistent with plasma concentrations reported in previous studies (Fig. S2). Measurable amisulpride plasma concentrations were obtained in 28 participants, including samples collected in participants subsequently lost at follow-up. Five of the 23 subjects with a determinable sampling time fell outside this range: four above the maximum curve and one below the minimum curve.

##### *Receptor occupancy modeling*

Receptor occupancy was obtained as non-displaceable binding potential ($BP_{ND}$) of $[^{11}C]$-PHNO:

$$BP_{ND} = \frac{f_{ND} B_{avail}}{K_D}$$

where $B_{avail}$ is the proportion of $D_2R$ available to be bound by $[^{11}C]$-PHNO (i.e., the fraction of receptors not bound by endogenous synaptic dopamine), $f_{ND}$ is the free fraction of $[^{11}C]$-PHNO in the brain and $\frac{1}{K_D}$ the affinity of ligand for the target. $BP_{ND}$ was obtained by kinetic modeling with a simplified reference tissue model (12, 13), using the whole cerebellum as a reference region due to its low content of dopaminergic neurons (14, 15). For each subject, we measured the magnitude of amisulpride-induced $D_2R$ blockade (i.e., $D_2R$ occupancy) bilaterally in each striatal sub-region. Specifically, this was quantified as the reduction in $BP_{ND}$ from the baseline condition ($BP_{ND}^{Baseline}$) to the post-amisulpride condition ($BP_{ND}^{Amisulpride}$), expressed as a percentage of $BP_{ND}^{Baseline}$:

$$\Delta BP_{ND} = 100 \times \frac{BP_{ND}^{Baseline} - BP_{ND}^{Amisulpride}}{BP_{ND}^{Baseline}} \%$$

We found an average (± SD) $D_2R$ occupancy ($\Delta BP_{ND}$) of 57.1% in the caudate (± 8.5%) and 49.4% in the putamen (± 5.3%). Fig. S3 shows parametric maps indicating average voxel-wise $D_2R$ occupancy achieved in the study.

The classical Hill equation was used to describe the relationship between drug plasma concentration and receptor occupancy. This equation is a direct model and assumes that free drug concentration equilibrates rapidly between the plasma, free brain, and target-bound compartments:

$$E = \frac{E_{max} \bullet C_p}{EC_{50} + C_p}$$

Where $E_{max}$ is the maximal effect of the drug, $C_p$ is the plasma concentration of the drug and $EC_{50}$ the drug plasma concentration that achieves 50% of receptor occupancy. PET receptor occupancy data were available for only four subjects. First, the model was used to estimate the population $EC_{50}$ parameters (for the caudate and putamen ROIs) using the RO measured with PET (Effect in the model equation) and the plasma concentration at the time of the PET scan for the four available subjects ($C_p$ in the model equation). Once the model parameters were estimated, they were applied in the equation to predict RO (caudate and putamen) for all subjects who did not undergo PET scanning. This prediction was performed using the measured, corrected plasma drug concentration; in this case, the unknown variable in the model was Effect, representing the RO to be predicted.

The fitting of PET receptor occupancy data returned a $EC_{50}$ value of 182.1 ng/mL for the putamen and 117.7 ng/mL for the caudate, in line with previous findings (16). Eighteen of the 23 participants had corrected plasma concentrations within the simulated concentration envelope (24–383 ng/mL, mean ± SD 183 ± 93 ng/mL); in these participants simulated $D_2R$ occupancy ranged from 11.6 to 67.7% in the putamen (mean ± SD 46.8 ± 14.3%) and from 16.9 to 76.5% in the caudate (mean ± SD 56.8 ± 14.9%). The neurovascular coupling analysis was performed in the 15 participants with both a usable plasma concentration and a regional CBF change, one of whom fell above the envelope. Fig. S4 shows results of the receptor occupancy simulation.

##### *Neurovascular coupling modeling*

Preclinical models (7, 17) have linked variation in cerebral blood volume (CBV) after $D_2R$ blockade with $D_2R$ occupancy using the following equation which was adapted to this study:

$$\Delta CBV = - N_2 \bullet B_{max,2} \bullet \vartheta(0)_{DA} \bullet \vartheta_{AM}$$

where positive variation in CBV ($\Delta CBV$) relates with amisulpride occupancy ($\vartheta_{AM}$), basal dopamine occupancy ($\vartheta(0)_{DA}$) and the local receptor density $B_{max,2}$ via an inhibitory neurovascular coupling constant ($N_2$) estimated for $D_2R$ antagonists (7) Previous studies have demonstrated that CBV and CBF are linked by a power law relationship (18, 19):

$$CBV = c \bullet CBF^{\beta}$$

Taking the two relationships together, we obtained the following relationship between CBF changes and receptor occupancy:

$$\Delta CBF = \alpha \bullet \vartheta_{AM}^{b}$$

where $\boldsymbol{\alpha}$**,** corresponding to $\frac{-N_2 \bullet B_{max,2} \bullet \vartheta(0)_{DA}}{c}$ in the model by Sander*, et al.* (7), is a parameter that includes all the constant values of that model, $b$ is the inverse of the parameter $\beta$ (mathematical reparameterization to simplify the fitting) and $\vartheta_{\boldsymbol{AM}}$ is the amisulpride receptor occupancy. Both $\alpha$ and $\beta$ were estimated from the data. Because $CBV = c \bullet CBF^{\beta}$ relates levels rather than differences, the relationship above is used as a power-law description of the occupancy-perfusion association. We finally tested whether this relationship was able to fit changes in CBF and receptor occupancy data in bilateral putamen and caudate ROIs in this dataset. Both absolute CBF and relative-to-global CBF (i.e., absolute CBF after regressing out gray matter CBF) differences were tested. This analysis required both a plasma concentration and a regional CBF change and was therefore performed in the 15 participants for whom both were available.

The models were statistically significant (F-statistics = 19.2, p-value < 0.001) for putamen and (F-statistics = 8.25, p-value < 0.01) for caudate. The exponent b of the power law model was 1.66 and 1.82 for putamen and caudate, respectively and both in line with previous preclinical findings in primates. These results were concordant with the one found by Sander et al. (7) on macaques, which returned a b = 1.7 for putamen and b = 1.4 for caudate in group 1 and b = 1.4 for putamen and b = 1.6 for caudate in group 2. Thus, also in our case the data showed a monotonically increasing relationship between receptor occupancy and CBF changes (Figure 2 in the main text) and also in this case this relationship was regional dependent within the striatum, with a higher R-square in the putamen (0.35) than in the caudate (0.17).

#### Mediation analysis

Amisulpride produced two dissociable striatal effects: increased perfusion and reduced putamen premotor connectivity. These effects raise the question of whether these lie on a common causal pathway to motor symptoms. We therefore tested, in an exploratory analysis, whether the drug-induced change in connectivity mediated a relationship between the change in striatal (putamen) perfusion and the change in parkinsonism (SAS). All variables were expressed as within-subject amisulpride-minus-placebo differences (n = 16, the imaging sample). We fitted a bootstrap mediation model (predictor: ΔCBF putamen; mediator: Δcluster connectivity; outcome: ΔSAS), estimating the indirect effect as $a \times b$ with 95% confidence intervals from 5,000 resamples.

The indirect effect was not significant ($a \times b = -0.01$, 95% CI [−0.06, +0.01], $p = 0.35$). Inspection of the component paths showed why: putamen perfusion change was unrelated to connectivity change ($a = +0.003$, $p = 0.41$) and had no total effect on symptoms ($c = -0.03$, $p = 0.36$). The only reliable path was the mediator→outcome link ($b = -4.30$, $p = 0.038$), i.e., the previously reported connectivity–symptom association, which held independently of perfusion. Consistent with this, perfusion and connectivity changes were themselves uncorrelated ($r = +0.22$, $p = 0.41$), and a Steiger test comparing the connectivity–symptom and perfusion–symptom correlations, though numerically favoring connectivity ($r = -0.56$ vs −0.24), did not reach significance ($p = 0.29$). Together these exploratory results provide no evidence that the connectivity change mediates an effect of perfusion change on motor symptoms (Fig. S5).

### Figures

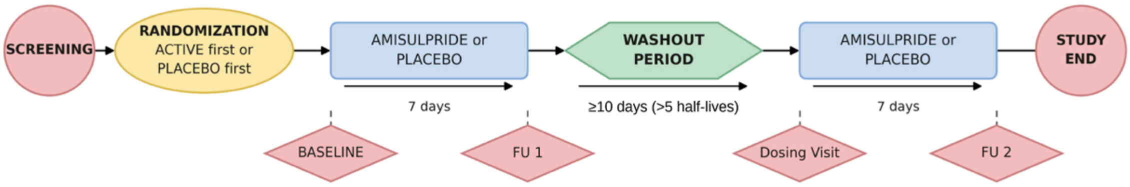


**Fig. S1. Study design.** Following screening, participants were randomized to treatment order (amisulpride or placebo first). Imaging and clinical assessment were performed at Baseline, before the first treatment period, and on the morning following the final dose of each 7-day treatment period (FU1, FU2). The two treatment periods were separated by a washout of at least 10 days.

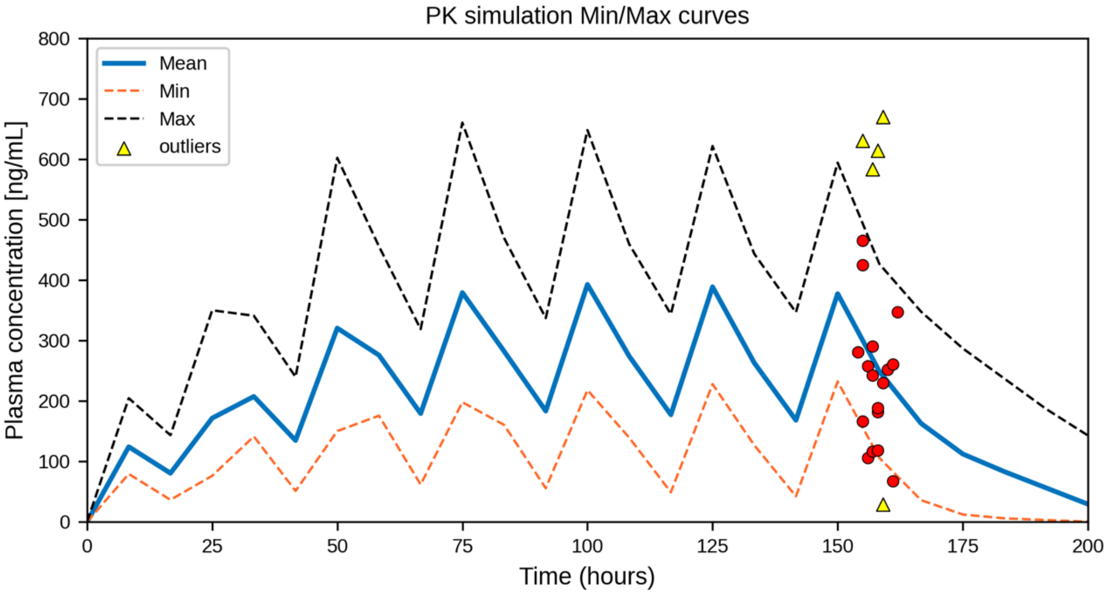


**Fig. S2. PK modeling.** Max, min and mean curves obtained with PK simulation. Red dots and yellow triangles indicate participants’ data. Red dots indicate participants which amisulpride plasma levels fell within the expected range. Yellow triangles indicate participants whose amisulpride plasma levels were outliers for the given distribution.

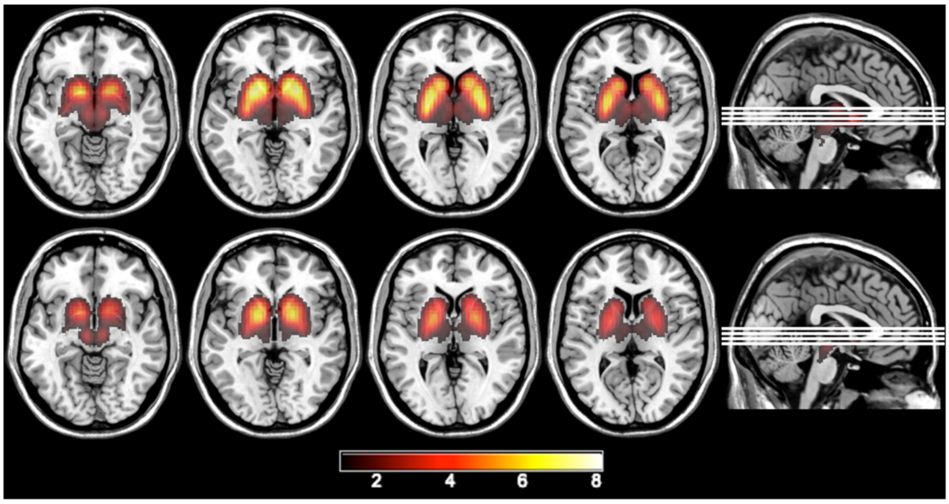


**Fig. S3. $D_2R$ occupancy.** Parametric maps showing average $BP_{ND}$ for BASELINE (top row) and ACTIVE (bottom row) sessions and indicating average voxel-wise receptor occupancy achieved in the study.

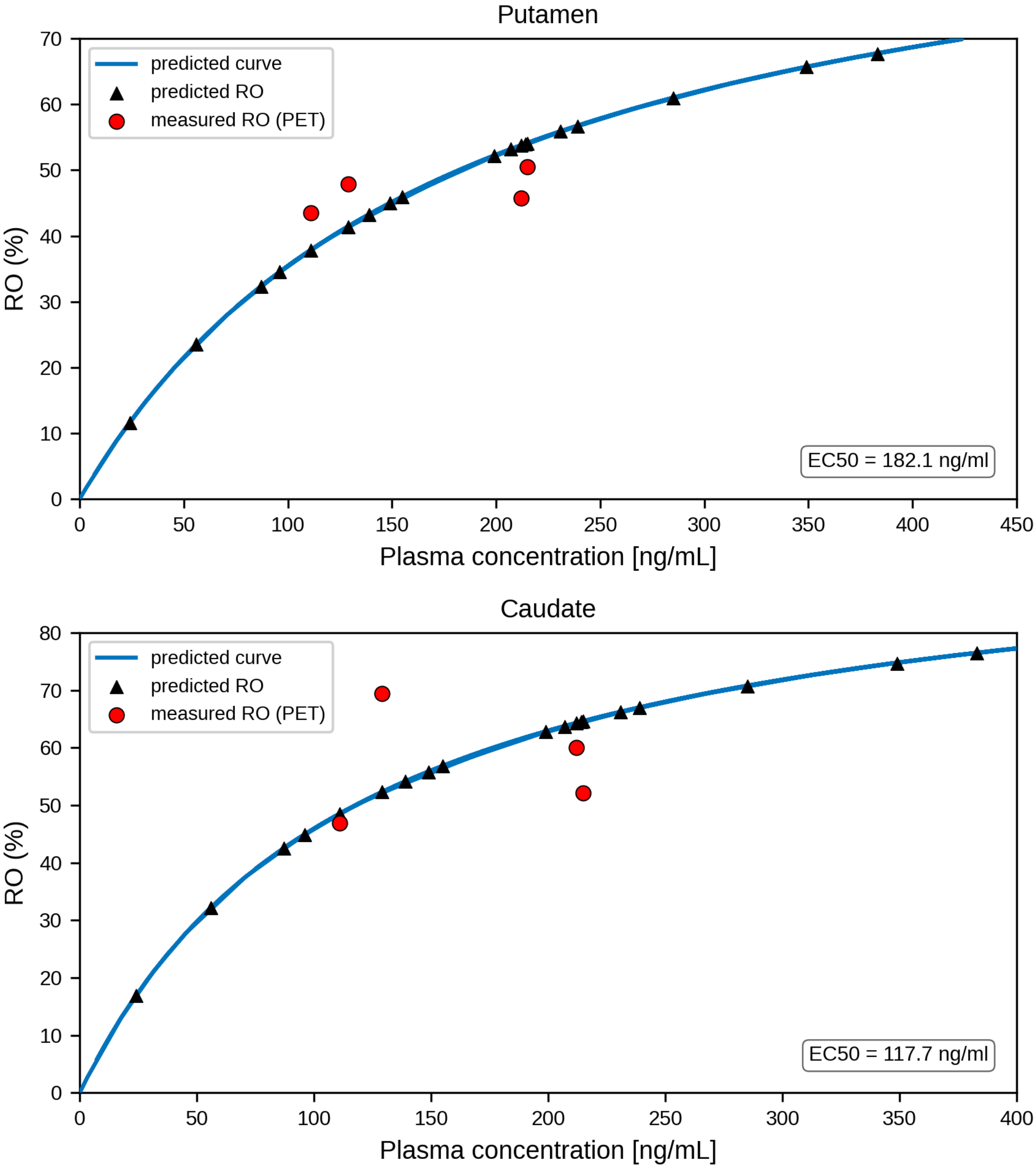


**Fig. S4. Receptor occupancy simulation.** Results of the receptor occupancy simulation for the putamen (top) and the caudate (bottom). Blue line indicates the predicted relationship between plasma amisulpride levels (ng/mL) and receptor occupancy (RO). Red circles indicate true data (RO calculated in this study), black triangles indicate predicted receptor occupancy corresponding to true amisulpride plasma level for all the subjects who did not have PET scans.

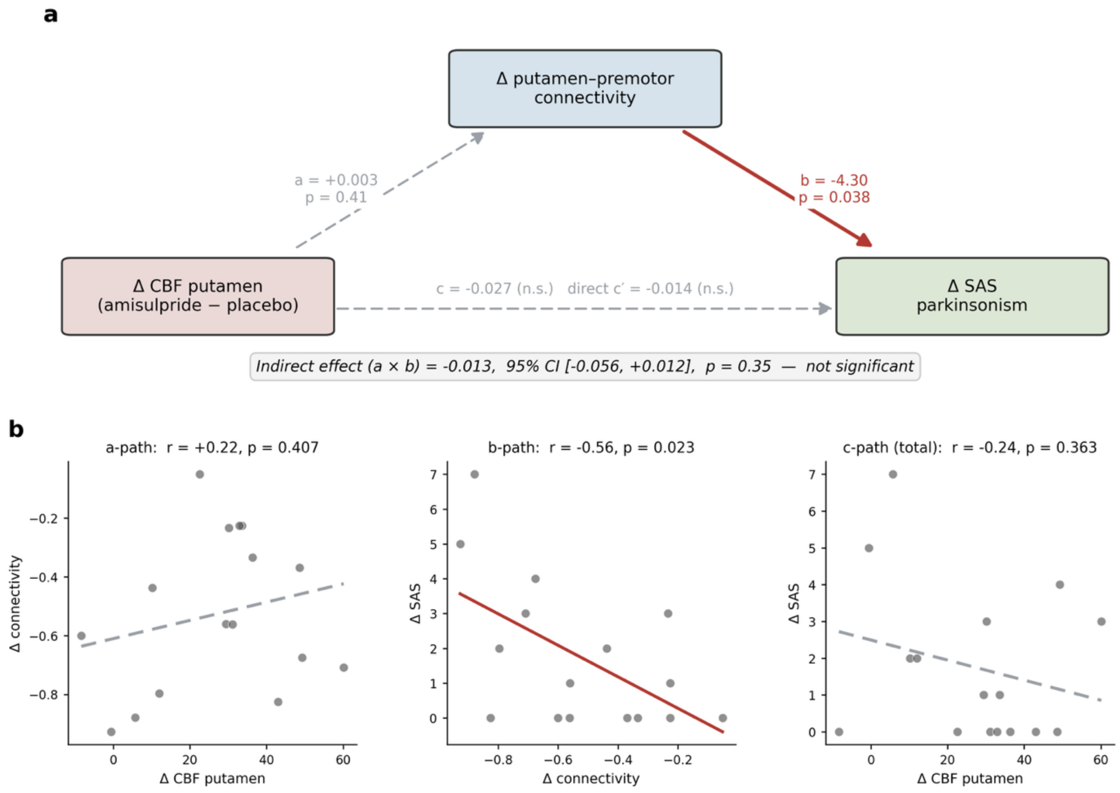


**Fig. S5. Mediation analysis: (a)** Path diagram testing whether the amisulpride-induced change in putamen–premotor connectivity mediated the relationship between the change in putamen perfusion and the change in motor symptoms (all variables expressed as amisulpride − placebo; $n = 16$). Arrows show the predictor→mediator ($a$), mediator→outcome ($b$), and predictor→outcome total ($c$) and direct ($c'$) paths, with unstandardized coefficients and $p$-values; the significant path is shown in solid red, non-significant paths in dashed gray. The indirect (mediated) effect ($a \times b$) was estimated with 5,000 bootstrap resamples and was not significant ($a \times b = -0.01$, 95% CI $[-0.06, +0.01]$, $p = 0.35$). **(b)** Scatterplots of the three component relationships (with least-squares fit lines): change in putamen CBF versus change in connectivity ($a$-path), change in connectivity versus change in SAS ($b$-path), and change in putamen CBF versus change in SAS ($c$-path, total effect). Only the connectivity→symptom path was significant ($b = -4.30$, $p = 0.038$; Pearson $r = -0.56$), corresponding to the connectivity–symptom association reported in the main analysis (Spearman $\rho = -0.51$, $p = 0.045$). Putamen perfusion change was unrelated to both connectivity ($a$: $p = 0.41$) and symptoms ($c$: $p = 0.36$).

### Tables

**Table S1. Local maxima of the voxel-wise perfusion analysis (AMISULPRIDE > PLACEBO).** Significant clusters from the whole-brain voxel-wise comparison of cerebral blood flow between conditions (AMISULPRIDE > PLACEBO; FSL *randomise*, 5,000 permutations, threshold-free cluster enhancement, family-wise-error–corrected $p < 0.05$). For each cluster we report the number of voxels, the MNI coordinates and *t*-value of the peak voxel, and the peak TFCE–FWE–corrected *p*-value. Anatomical locations were obtained by querying the peak coordinates and the cluster mask against the Harvard-Oxford Subcortical Structural Atlas with FSL atlasquery; both peaks localized to the putamen with 99% probability, and both clusters extended into the caudate. The reverse contrast (AMISULPRIDE < PLACEBO) yielded no significant clusters.

| Cluster | Voxels | Peak MNI (x, y, z) | Peak t | p (TFCE-FWE) | Peak location | Cluster extent |
| --- | --- | --- | --- | --- | --- | --- |
| 1 | 1369 | −22, −6, 10 | *8.01* | 0.002 | Left putamen | Putamen, extending into the insular cortex, caudate and pallidum |
| 2 | 357 | 26, −2, 10 | *6.72* | 0.015 | Right putamen | Putamen, extending into the caudate and accumbens |

**Table S2. Significant clusters of the putamen-seed functional connectivity analysis (AMISULPRIDE < PLACEBO).** Clusters showing reduced putamen-seed resting-state functional connectivity under amisulpride relative to placebo (FSL *randomise*, 5,000 permutations, threshold-free cluster enhancement, family-wise-error–corrected $p < 0.05$; drug administration order and mean framewise displacement included as covariates of no interest). For each cluster we report the number of voxels and the MNI coordinates and *t*-value of the peak voxel. Anatomical locations were obtained by querying the peak coordinates and the cluster mask against the Harvard-Oxford Cortical Structural Atlas with FSL *atlasquery*. The reverse contrast (AMISULPRIDE > PLACEBO) yielded no significant clusters; no significant clusters were found for the caudate seed.

| Cluster | Voxels | Peak MNI (x, y, z) | Peak t | p (TFCE-FWE) | Anatomical location |
| --- | --- | --- | --- | --- | --- |
| 1 | 414 | −48, 2, 26 | *6.57* | 0.014 | Left precentral gyrus |
| 2 | 7 | −38, −8, 0 | *5.39* | 0.046 | Left insula (posterior division) |
